# Lucky bamboo (*Dracaena sanderiana*) infusion as an oviposition attractant for *Aedes aegypti* and *Aedes albopictus* in a low-cost ovitrap: laboratory screening and paired household field evaluation in Hanoi, Vietnam

**DOI:** 10.64898/2026.12.09.26370057

**Authors:** Dung Van Nguyen, Canh Dinh Hoang, Thieu Quang Nguyen, Phuc Quang Tran, Trang Minh Dao, Duy Le Bui, Tuan Van Nguyen, Diep Tran Bich Nguyen, Thuong Thi Tran, Thang Quyet Vu, Hidekazu Takagi, Takeshi Annoura, Yoshimasa Maeno, Doanh Ngoc Nguyen, Ngan Vuong, Viet Long Bui

## Abstract

**Background:** Ovitraps are a cheap and widely used tool for monitoring the dengue vectors *Aedes aegypti* and *Aedes albopictus*, but their sensitivity depends on how attractive they are compared with the many water containers around houses. Natural plant infusions can increase egg collections, but the most effective materials vary between regions, and few have been tested in Vietnam. We aimed to identify a safe, inexpensive and locally available oviposition attractant and to evaluate it under household conditions in Hanoi.

**Methods:** A low-cost ovitrap was built from a plastic container, a foam float, stainless-steel mesh and softwood paddles. In the laboratory, seven body and float colour combinations and four candidate attractants (lucky bamboo [*Dracaena sanderiana*], goosegrass [*Eleusine indica*], crushed *Aedes* eggs and crushed adult females) were tested with colony *Ae. aegypti* and *Ae. albopictus* in choice tests with five replicates each. In the field, a red trap baited with lucky bamboo infusion and an identical unbaited trap were placed 20 cm apart indoors and outdoors in 50 households in Dai Mo ward, Hanoi, and checked weekly for 12 weeks (July to November 2026). Egg counts were compared with quasi-Poisson models (laboratory), and with Wilcoxon signed-rank tests and Poisson generalised estimating equations paired by household (field).

**Results:** Float colour had a larger effect than body colour: a red float increased egg counts 4.6-fold for *Ae. aegypti* and 3.1-fold for *Ae. albopictus*. Lucky bamboo was the most attractive infusion for *Ae. aegypti* (rate ratio [RR] 5.2 versus tap water, 95% CI 4.4-6.3) and goosegrass for *Ae. albopictus* (RR 3.3, 2.7-4.0), with lucky bamboo second (RR 2.5, 2.1-3.1); crushed eggs had no effect. In the field, the baited trap collected more eggs than the unbaited trap in all 50 households for *Ae. aegypti* indoors (2,870 versus 389 eggs; RR 7.4, 6.1-8.9) and *Ae. albopictus* outdoors (4,604 versus 573 eggs; RR 8.0, 6.7-9.6). Eggs collected indoors were mostly *Ae. aegypti* (81%) and those collected outdoors mostly *Ae. albopictus* (93%).

**Conclusions:** Lucky bamboo infusion is a cheap, non-toxic and locally available oviposition attractant that markedly increased the number of *Aedes* eggs collected by household ovitraps in Hanoi. Traps for dengue vector surveillance should be placed both indoors and outdoors. The effect of baited traps on vector populations remains to be evaluated.

## Introduction

Dengue is the most widespread mosquito-borne viral disease of humans, with an estimated 390 million infections each year [1]. Vietnam carries a substantial share of this burden: dengue has been estimated to cause about 40,000 disability-adjusted life years and an economic loss of nearly US$95 million a year in the country [2]. Hanoi has experienced large outbreaks in recent years, including the 2017 epidemic, the largest in northern Vietnam for two decades [3], and an even larger outbreak in 2019 [4]. Dengue viruses are transmitted mainly by *Aedes aegypti* and, to a lesser extent, by *Aedes albopictus*, both of which are widespread in Vietnam [5]. Population growth, unplanned urbanisation and suboptimal mosquito control in cities continue to drive the expansion of dengue [6].

Without a specific antiviral treatment, dengue prevention relies largely on vector control, and in residential houses this is still done mainly with chemical insecticides. Repeated insecticide use raises concerns for human and animal health and for the environment, and it selects for resistance. In Vietnam, *Ae. aegypti* populations now carry knockdown-resistance mutations and show strong resistance to pyrethroids [7,8]. Safe, non-insecticidal tools for monitoring and controlling *Aedes* populations are therefore needed.

Ovitraps, containers that mimic the breeding sites of container-breeding *Aedes*, have been used for decades as a sensitive and inexpensive surveillance tool [9], and the number of eggs they collect provides an indirect index of adult abundance that compares well with larval surveys and adult traps [10,11]. A key limitation is that ovitraps must compete with the many natural and artificial water containers around houses, and gravid females spread their eggs among several sites [12,13]. Their performance can be improved by making them more attractive: by changing their colour [14], adding an adhesive surface [15], adding a larvicide or insecticide that kills the progeny or the ovipositing female [9,16], or adding organic infusions, which significantly increase the number of eggs collected under field conditions [17,18].

Many natural oviposition attractants have already been described. Gravid *Aedes* females are guided to water containers by chemical cues from decaying plant material, from the microbes that grow on it and from conspecific immature stages [19,20]. Infusions of hay [17], grasses [18,21], oak leaves [22] and bamboo leaves [23] increase the number of eggs collected in ovitraps, largely through volatile compounds produced by bacteria during fermentation [24,25]. More recently, plant materials that are freely available locally, such as wax apple leaves in Taiwan [26] and banana, neem and grass in Kenya [27], have been tested as ovitrap baits suitable for community use. Such attractants have important advantages over chemical control: they are cheap or free, non-toxic to people and domestic animals and biodegradable, and they release no insecticide into the household environment, so they add no selection pressure for insecticide resistance. However, their attractiveness differs between plant species, mosquito species, fermentation conditions and regions [18,20], and most of the materials tested elsewhere are not commonly available in Vietnamese cities. A safe, inexpensive and locally sourced attractant therefore needs to be identified and tested under local conditions. Lucky bamboo (*Dracaena sanderiana*), an ornamental plant sold cheaply throughout Vietnam and often kept in water, is a promising candidate: it is closely associated with *Ae. albopictus* in its trade and cultivation [28,29], but to our knowledge it has not been tested as an ovitrap attractant.

This study aimed to identify a natural, safe, inexpensive and locally available oviposition attractant that increases the number of *Aedes* eggs collected by a low-cost ovitrap made from local materials for use in residential houses. We first selected the trap colour under laboratory conditions, then screened four candidate attractants in the laboratory, and finally evaluated the most promising attractant in households in Hanoi, Vietnam, by comparing identical traps with and without it.

## Materials and methods

### Study design and setting

The study had three parts: a laboratory test of trap colour, a laboratory screening of candidate attractants, and a paired field evaluation of the selected attractant. The laboratory tests were carried out at the Department of Entomology, National Institute of Malariology, Parasitology and Entomology (NIMPE), Hanoi. The field evaluation was carried out in Dai Mo ward, Hanoi, from July to November 2026. Dai Mo ward was selected because it had reported dengue outbreaks within the previous five years, had a high density of *Aedes* mosquitoes and a wide variety of *Aedes* breeding sites.

### Ovitrap design

The ovitrap consisted of a body and a float (Fig 1). The body was a cylindrical plastic container 15 cm in diameter and 20 cm high, with two overflow holes 0.5 cm in diameter on opposite sides. The float was a ring of foam rubber with an outer diameter of 14.5 cm and a central opening 8 cm in diameter, covered by a disc of stainless-steel mesh (144 openings per cm^2^, 8.5 cm in diameter). Two softwood paddles (0.5 × 2.5 × 6 cm) were fixed upright in slots on the float, with their lower ends in contact with the water so that they remained moist. The float and paddles served as the oviposition substrate. Eggs that fall into the water can hatch, but the stainless-steel mesh prevents any adult that emerges inside the trap from escaping.

**Figure 1.**
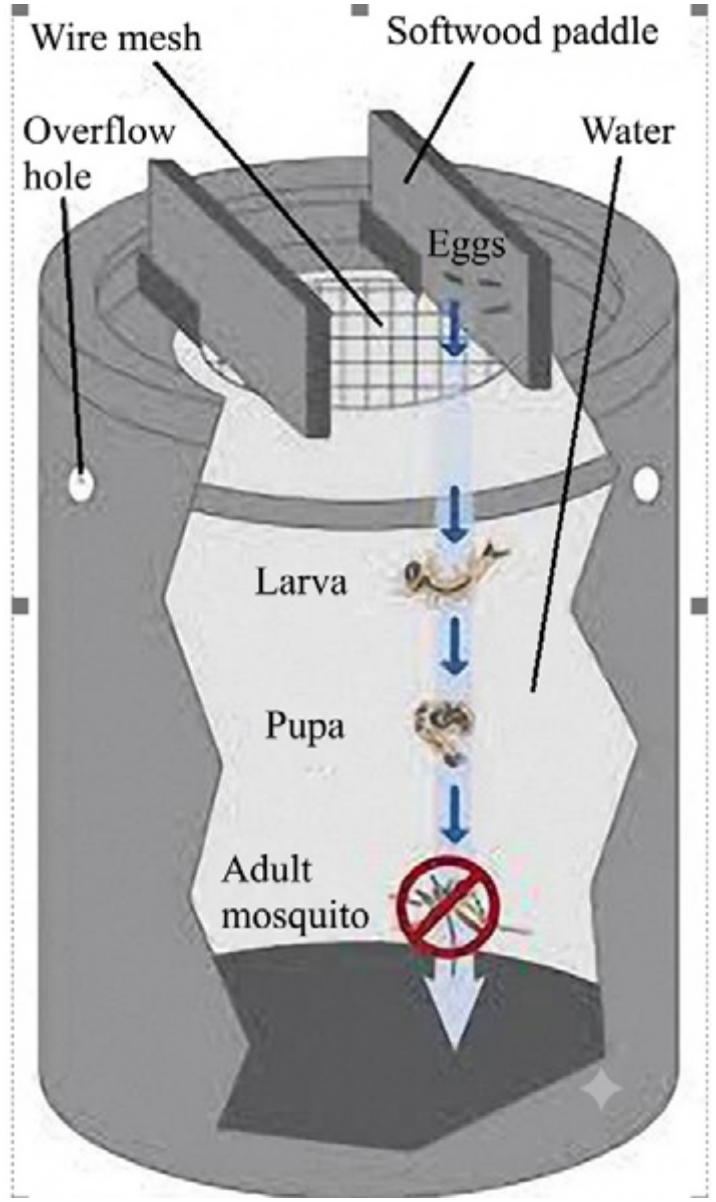
Design of the ovitrap. The float, made of foam rubber with a central stainless-steel mesh, carries two softwood paddles on which females lay eggs. Larvae and pupae develop in the water below the mesh, and the mesh prevents emerging adults from escaping.

### Mosquitoes

Laboratory tests used colony strains of *Ae. aegypti* and *Ae. albopictus* maintained at the Department of Entomology, NIMPE. Adult females were blood-fed on mice, and 100 gravid females that had fed to repletion and were developing eggs were used in each test. Tests were carried out at 25-27 °C and 80-90% relative humidity, with dechlorinated tap water.

### Laboratory test of trap colour

Three colours (white, red and black) were used for the trap body and the float, giving the seven combinations listed in Table 1. One trap of each combination was filled with tap water to just below the overflow holes and placed in a clean net cage (1.5 × 2 × 2 m) at fixed positions (Figủe 2a), and 100 gravid females were released into the cage. Eggs in each trap were counted after 24, 48 and 72 hours and then weekly until all mosquitoes in the cage had died, and the total number of eggs per trap was recorded. The test was carried out separately for each species, with five replicates per species.

**Table 1.**
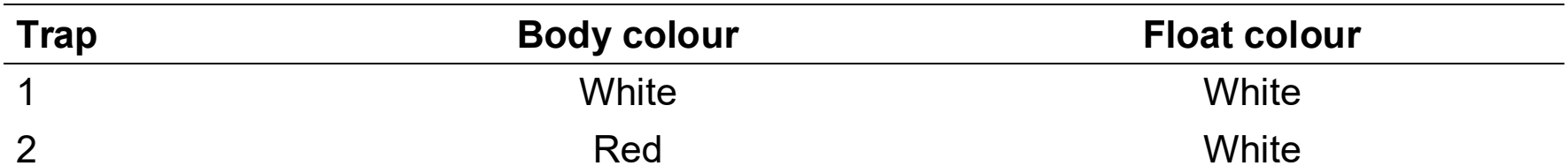
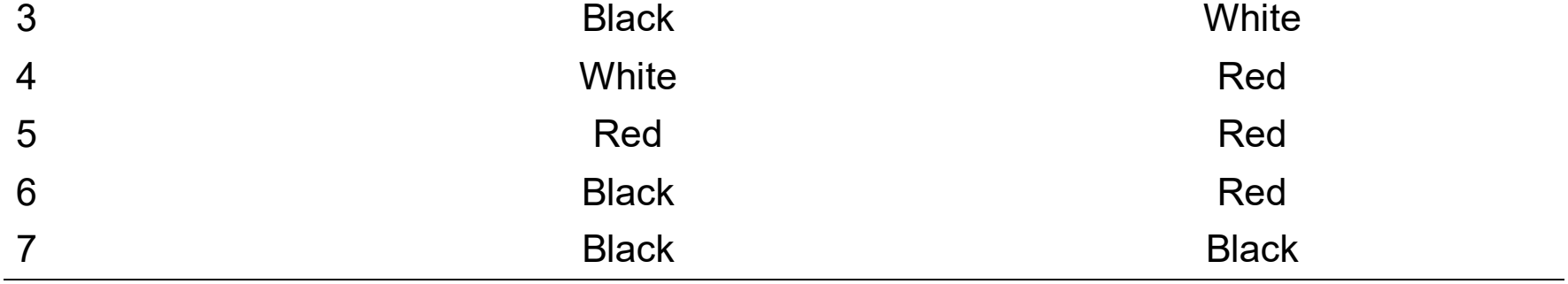
Body and float colour combinations tested in the laboratory.

| **Trap** | **Body colour** | **Float colour** |
|---|---|---|
| 1 | White | White |
| 2 | Red | White |
| 3 | Black | White |
| 4 | White | Red |
| 5 | Red | Red |
| 6 | Black | Red |
| 7 | Black | Black |

### Laboratory screening of attractants

Candidate attractants were chosen on the basis of routine entomological surveys in the national dengue control programme and previous studies, giving priority to materials of natural origin. Four materials were tested in red traps (red body and red float): goosegrass (*Eleusine indica*), whole plants, 10 g per trap; lucky bamboo (*Dracaena sanderiana*), two crushed stem pieces, 20 g per trap; crushed *Aedes* eggs, 30 eggs per trap; and crushed dead adult females, 30 per trap. The control trap contained dechlorinated tap water only. Each trap was filled with water to the overflow line and the material was added. The four baited traps were placed near the four corners of a clean net cage (2 × 2 × 1.8 m) and the control trap in the centre (Fig 2b), and 100 gravid females were released. Eggs were counted as in the colour test. The test was carried out separately for each species, with five replicates per species. The attractant that collected the most eggs of *Ae. aegypti*, the main dengue vector, was selected for the field evaluation.

**Fig 2.**
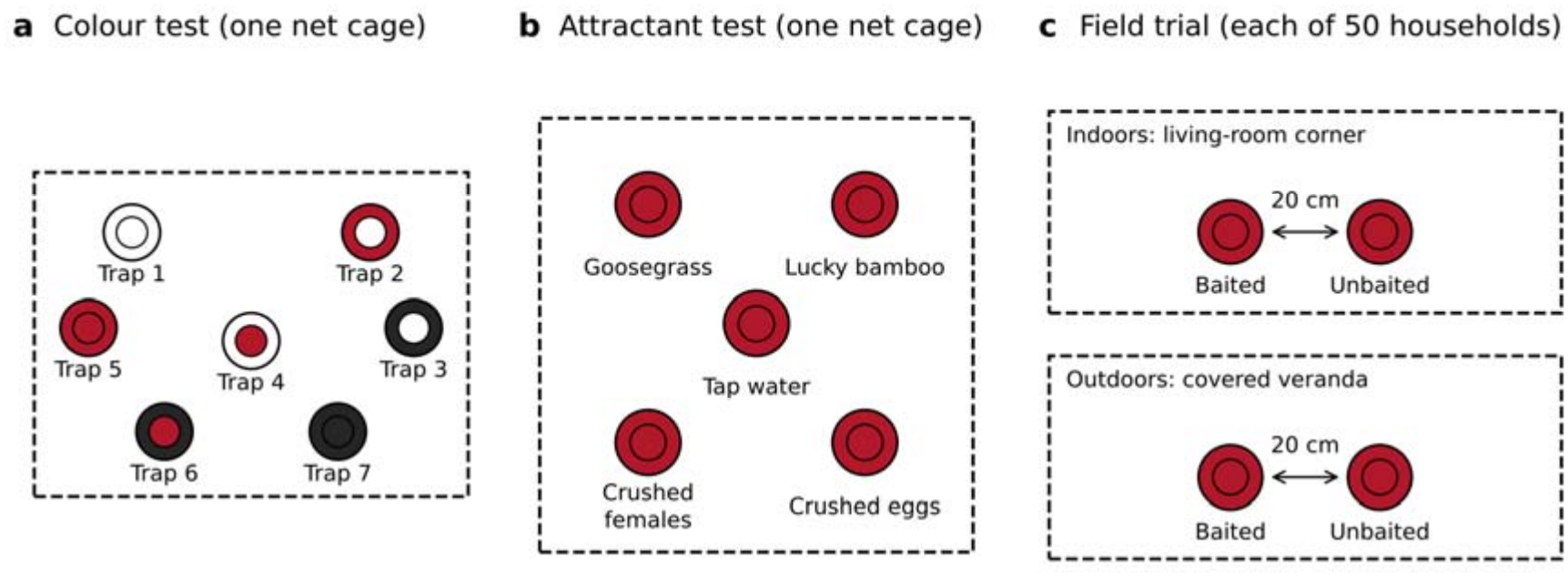
Layout of the tests (schematic, not to scale). Each trap is drawn as an outer ring (body colour) and an inner disc (float colour). (a) Colour test: one trap of each of the seven colour combinations (Table 1) in one net cage (1.5 × 2 × 2 m). (b) Attractant test: four red traps with candidate attractants near the corners and a red tap-water control in the centre of one net cage (2 × 2 × 1.8 m). (c) Field evaluation: in each of 50 households, a baited (lucky bamboo) and an unbaited red trap placed 20 cm apart in a living-room corner and on a covered veranda.

### Field evaluation

Fifty households at least 10 m apart (measured from the gate) were selected in Dai Mo ward. In each household, two pairs of red traps were set (Fig 2c). Indoors, two traps were placed 20 cm apart in a convenient corner of the living room that was sheltered from wind, slightly dark and did not interfere with daily activities. Outdoors, two traps were placed 20 cm apart in a covered veranda area. In each pair, one trap (baited) contained tap water and lucky bamboo (two crushed stem pieces, 20 g), and the other (unbaited) contained tap water only. Apart from the infusion, the two traps of a pair were identical.

Traps were inspected weekly for 12 weeks. At each inspection, eggs on the float, paddles, water surface and inner wall of the trap, together with any larvae and pupae in the trap, were counted and collected (all counted as eggs). The water and lucky bamboo were then replaced and the traps returned to the same positions. Eggs and larvae were reared in the laboratory to identify the species.

### Statistical analysis

Data were entered in Microsoft Excel and analysed in Python 3.13 (SciPy 1.18 and statsmodels 0.15). Statistical significance was set at p < 0.05.

Laboratory tests: the number of eggs per trap in each replicate was analysed with a Poisson regression model with a correction for overdispersion (quasi-Poisson), with trap type (colour combination or attractant) as the explanatory variable and replicate (cage) as a blocking factor. Results are presented as rate ratios (RR) with 95% confidence intervals (CI) relative to a reference trap: the black-body, black-float trap in the colour test and the tap-water trap in the attractant test. The trap with the most eggs was also compared with each other trap with the same model. The separate effects of body colour and float colour were estimated from the four traps that form a 2 × 2 factorial design (white or red body, white or red float), including their interaction. The attractiveness of each material was also expressed as the oviposition activity index, OAI = (Nt - Nc)/(Nt + Nc), where Nt and Nc are the total numbers of eggs in the baited and control traps [30]; a positive OAI indicates attraction.

Field evaluation: the total number of eggs of each species per household over the 12 weeks was summarised as mean, standard deviation (SD), 95% CI of the mean, median and interquartile range (IQR). Because egg counts in most groups were not normally distributed (Shapiro-Wilk test), baited and unbaited traps at the same location, and indoor and outdoor traps, were compared with the Wilcoxon signed-rank test paired by household. The rate ratio between baited and unbaited traps was estimated from weekly counts with a generalised estimating equation (GEE) with a Poisson distribution, an exchangeable correlation structure within households, adjustment for week and robust standard errors, separately for each species and location. Weekly trap positivity was calculated as the proportion of trap-weeks with at least one egg.

### Ethics statement

The study protocol was approved by the Institutional Review Board of the National Institute of Malariology, Parasitology and Entomology (Decision No. 707/QĐ-VSR, 29 June 2026). Informed consent was obtained from the head of each participating household before traps were placed.

## Results

### Trap colour

For *Ae. aegypti*, the trap with a red body and a red float collected the most eggs (mean 631.0 per replicate), significantly more than each of the other six traps (p < 0.05), including the black-body, black-float trap (506.6; RR 1.25, 95% CI 1.04-1.49) (Table 2). For *Ae. albopictus*, the red-red trap also collected the most eggs (594.8) and significantly more than the five traps with a white body or float or a black body with a red float (p < 0.05), but the difference from the black-black trap (507.8; RR 1.17, 0.83-1.66) was not statistically significant (p = 0.37).

**Table 2.**
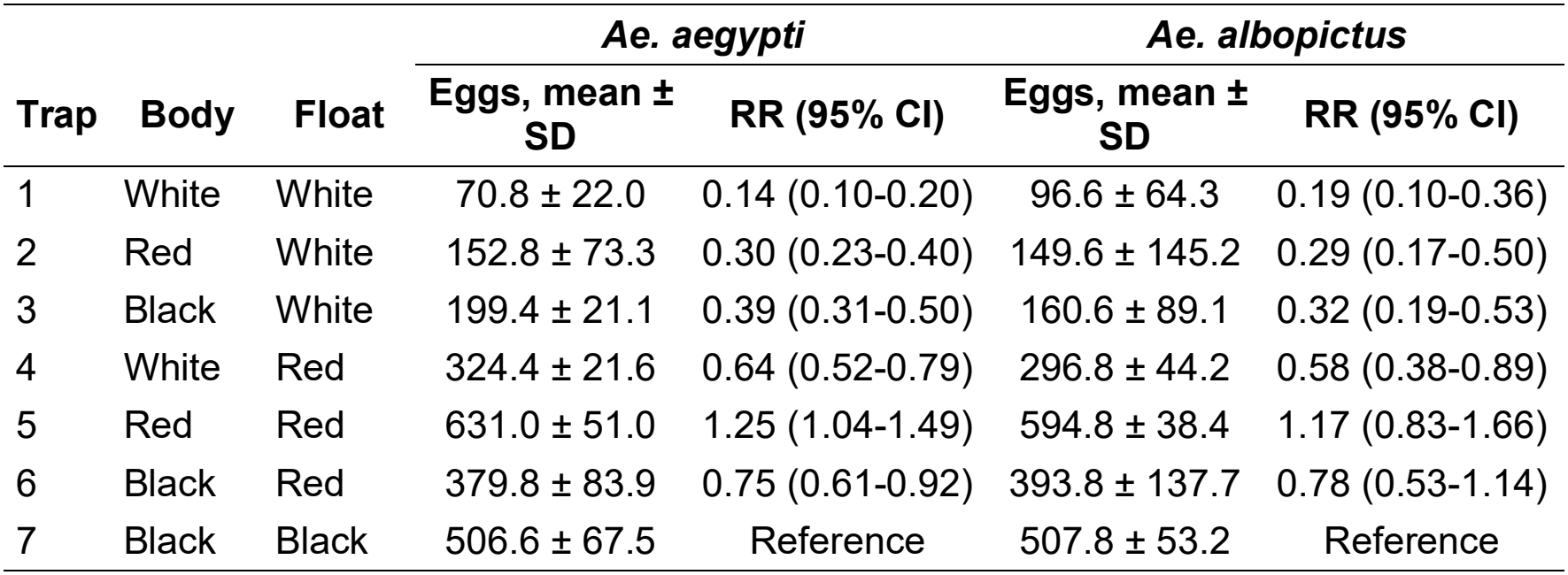
Eggs laid by *Aedes aegypti* and *Aedes albopictus* in ovitraps of different colours (laboratory choice test, five replicates)

In the 2 × 2 factorial subset, float colour had a larger effect than body colour. Compared with white, a red float increased egg counts 4.6-fold for *Ae. aegypti* (RR 4.58, 3.11-6.76) and 3.1-fold for *Ae. albopictus* (RR 3.07, 1.55-6.10), whereas a red body increased egg counts 2.2-fold for *Ae. aegypti* (RR 2.16, 1.41-3.30) and had no clear effect for *Ae. albopictus* (RR 1.55, 0.72-3.32). There was no interaction between body and float colour in either species. The red-red trap was used in all subsequent tests.

### Attractants

For *Ae. aegypti*, traps with lucky bamboo collected the most eggs (mean 743.8 per replicate), 5.2 times as many as the tap-water control (142.2; RR 5.23, 4.35-6.29; OAI 0.68) and significantly more than crushed females (486.6), goosegrass (478.8) and crushed eggs (159.6) (all P < 0.001) (Table 3). For *Ae. albopictus*, goosegrass collected the most eggs (591.2; RR 3.31, 2.72-4.02; OAI 0.54), followed by lucky bamboo (449.0; RR 2.51, 2.05-3.07; OAI 0.43); the difference between goosegrass and lucky bamboo was statistically significant (P < 0.001). Crushed eggs did not increase egg counts compared with the control in either species (P = 0.33 for *Ae. aegypti* and P = 0.75 for *Ae. albopictus*). Lucky bamboo was selected for the field evaluation because it was the most attractive material for *Ae. aegypti*, the main dengue vector, and it also clearly increased egg counts of *Ae. albopictus*.

**Table 3.** Eggs laid by *Aedes aegypti* and *Aedes albopictus* in red ovitraps with different attractants (laboratory choice test, five replicates)

|  | ***Ae. aegypti*** |  |  | ***Ae. albopictus*** |  |  |
| **Attractant** | **Eggs, mean ± SD** | **RR (95% CI)** | **OAI** | **Eggs, mean ± SD** | **RR (95% CI)** | **OAI** |
|---|---|---|---|---|---|---|
| Lucky bamboo (*Dracaena sanderiana*) | 743.8 ± 58.0 | 5.23 (4.35-6.29) | 0.68 | 449.0 ± 45.2 | 2.51 (2.05-3.07) | 0.43 |
| Goosegrass (*Eleusine indica*) | 478.8 ± 54.5 | 3.37 (2.78-4.08) | 0.54 | 591.2 ± 28.8 | 3.31 (2.72-4.02) | 0.54 |
| Crushed adult females | 486.6 ± 35.1 | 3.42 (2.82-4.15) | 0.55 | 374.4 ± 29.7 | 2.09 (1.70-2.58) | 0.35 |
| Crushed eggs | 159.6 ± 26.3 | 1.12 (0.89-1.42) | 0.06 | 185.8 ± 47.0 | 1.04 (0.82-1.32) | 0.02 |
| Tap water (control) | 142.2 ± 30.9 | Reference | - | 178.8 ± 39.8 | Reference | - |

RR, rate ratio relative to the tap-water control, from a quasi-Poisson model with replicate as a blocking factor. OAI, oviposition activity index = (Nt - Nc)/(Nt + Nc), from total eggs over five replicates.

### Field evaluation

Over 12 weeks, the baited traps collected 8,356 eggs and the unbaited traps 1,217 eggs. For the dominant species at each location, the baited trap collected more eggs than the unbaited trap in every one of the 50 households: *Ae. aegypti* indoors (2,870 versus 389 eggs; RR 7.37, 95% CI 6.13-8.87; OAI 0.76) and *Ae. albopictus* outdoors (4,604 versus 573 eggs; RR 8.04, 6.73-9.59; OAI 0.78) (Table 4, Fig 3). For the less common species at each location, the advantage of the baited trap was smaller but still clear: *Ae. albopictus* indoors (RR 3.44, 2.79-4.23; more eggs in the baited trap in 41 households and equal numbers in 7) and *Ae. aegypti* outdoors (RR 3.52, 2.54-4.88; 35 and 11 households). All baited-unbaited differences were statistically significant (Wilcoxon signed-rank test, p < 0.001).

**Fig 3.**
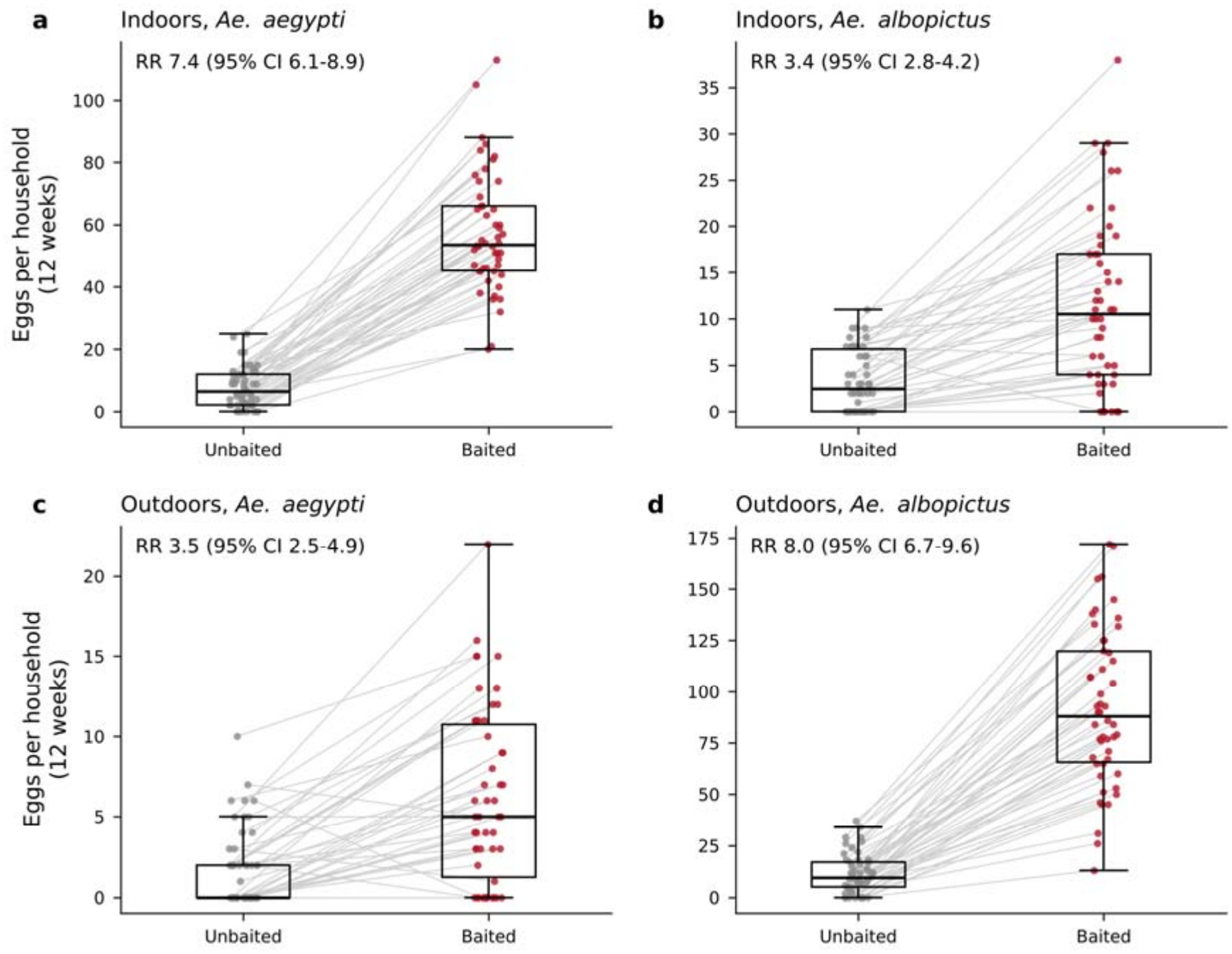
*Aedes* eggs collected per household over 12 weeks by baited (lucky bamboo) and unbaited ovitraps placed side by side, Dai Mo ward, Hanoi (n = 50 households). (a) Indoors, *Ae. aegypti*; (b) indoors, *Ae. albopictus*; (c) outdoors, *Ae. aegypti*; (d) outdoors, *Ae. albopictus*. Grey lines join the two traps of one household; boxes show the median and interquartile range, and whiskers extend to 1.5 times the interquartile range. RR, rate ratio of baited to unbaited trap from a Poisson generalised estimating equation on weekly counts. Note the different y-axis scales.

**Table 4.**
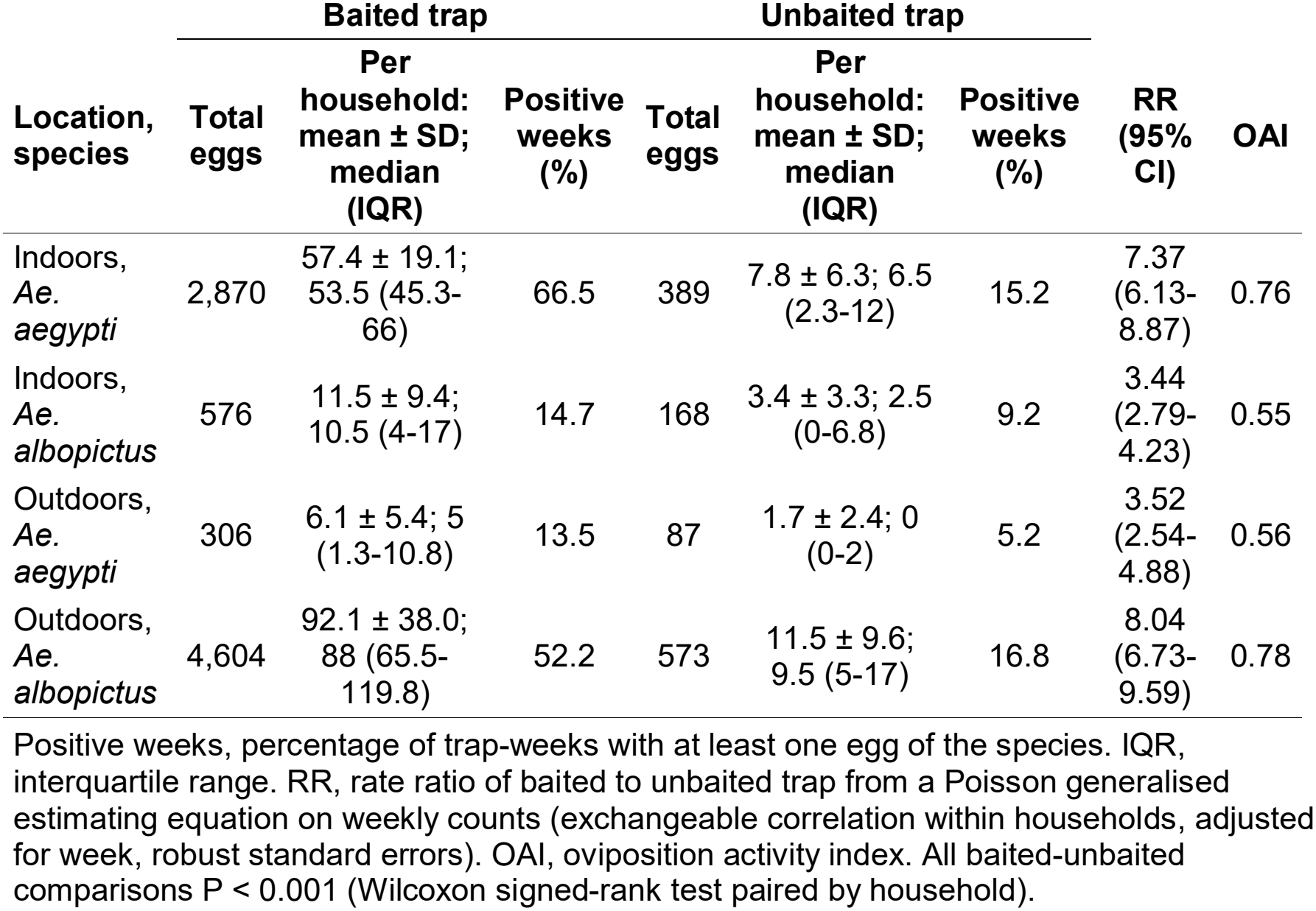
*Aedes* eggs collected by baited (lucky bamboo) and unbaited ovitraps placed side by side in 50 households, Dai Mo ward, Hanoi, over 12 weeks.

Baited traps were also positive more often. In an average week, 66.5% of indoor baited traps contained *Ae. aegypti* eggs, compared with 15.2% of indoor unbaited traps, and 52.2% of outdoor baited traps contained *Ae. albopictus* eggs, compared with 16.8% of outdoor unbaited traps.

The two species were clearly separated by location. Of all eggs collected indoors, 81.4% were *Ae. aegypti*, whereas 92.9% of eggs collected outdoors were *Ae. albopictus*. *Ae. aegypti* eggs were significantly more numerous indoors than outdoors, and *Ae. albopictus* eggs significantly more numerous outdoors than indoors, in both baited and unbaited traps (Wilcoxon signed-rank test, P < 0.001 for each comparison).

## Discussion

This study shows that a low-cost ovitrap built from locally available materials in Hanoi can be made markedly more attractive to gravid *Aedes* females through two simple changes: a red float and a plant infusion. In the laboratory, the red-body, red-float combination collected the most eggs of both species, and in a 12-week paired field trial in 50 households the trap baited with lucky bamboo collected about seven to eight times more eggs of the locally dominant species than an identical unbaited trap. Because the trap is made from a plastic container, foam, stainless-steel mesh and softwood, needs no electricity, CO_2_ or insecticide, and is serviced once a week, it may be a practical option for routine surveillance in Vietnamese households.

Color of the oviposition substrate mattered more than color of the container. In the balanced 2 × 2 subset, a red float increased egg counts about 4.6-fold for *Ae. aegypti* and 3.1-fold for *Ae. albopictus*, whereas a red body had a smaller effect for *Ae. aegypti* and no clear effect for *Ae. albopictus*. This is biologically plausible: the float and paddles are where females land and lay eggs, so their appearance at the water line acts as a close-range cue, while the container body mainly works at a distance. Compared with the all-black trap, the all-red trap collected 25% more *Ae. aegypti* eggs, but the gain for *Ae. albopictus* was not statistically significant. *Aedes* females generally prefer dark, low-reflectance containers that contrast with their surroundings [31]. A previous study with mosquitoes from Phu Yen, Vietnam, found that both species preferred black over red and green cups [14], and red has long been used for standard ovitraps in China [21]. A recent study showed that a long-wavelength opsin gene is needed for *Ae. albopictus* to recognise red containers [31], so red is perceived by ovipositing females; we hypothesise that a red surface offers a similar low reflectance and contrast to black for a searching female, while remaining easy for householders and field staff to see. Together, these results suggest that red is at least as attractive as black for a household trap, with a modest advantage for *Ae. aegypti*, and that the float should be kept red in future designs.

Among the attractants, the best choice differed between the two species. For *Ae. aegypti*, lucky bamboo infusion was the most attractive, followed by crushed adult females and goosegrass, whereas for *Ae. albopictus* goosegrass was the most attractive and lucky bamboo ranked second. Plant infusions attract gravid *Aedes* mainly through volatile compounds produced by bacteria that decompose the plant material, and the composition of these bacterial communities determines how attractive an infusion is [23]. Bacterial isolates from bamboo-leaf infusions attract both *Ae. aegypti* and *Ae. albopictus*, but only within a certain range of cell densities [25]. This dependence on fermentation time and bacterial density may explain why grass infusions increased *Ae. albopictus* egg collections in the laboratory but had weaker or inconsistent effects in the field elsewhere [21], and it underlines the need to standardise how the lucky bamboo material is prepared and replaced. Lucky bamboo has a long association with *Ae. albopictus*. Shipments of the plant kept in standing water carried the species from southern China to California [28,32] and repeatedly to the Netherlands and other European countries, where lucky bamboo greenhouses are now routine targets of invasive-mosquito surveillance [29,33,34]. *Aedes* eggs are laid on lucky bamboo stalks [35], and adult *Ae. albopictus* can use the plant as a sugar source, surviving about three times longer than on water alone [36]. The plant also hosts root-associated bacteria, including *Bacillus* and *Enterobacter* species [37], and a *Bacillus* isolate from an organic infusion has been shown to stimulate oviposition by *Ae. albopictus* [24]; such bacteria may contribute to the attractiveness of lucky bamboo infusion, but this remains to be tested. Unlike hay or many grass infusions, lucky bamboo is sold widely as an ornamental plant in Vietnam, which makes it cheap and easy to obtain. Crushed conspecific eggs had no measurable effect in either species. This agrees with a field study in Timor-Leste, where an egg-derived compound (dodecanoic acid) did not make ovitraps more attractive to *Ae. albopictus* than water alone [38]. In natural containers, the conspecific cue that attracts *Ae. aegypti* comes mainly from living larvae and pupae [39]. The moderate response to crushed adult females is more likely due to organic decomposition and bacterial growth than to a species-specific signal. Because the field trial used only lucky bamboo, its advantage for *Ae. albopictus* in households has been shown against water but not against goosegrass; a mixed infusion of both plants deserves testing.

In the field, the baited trap collected more eggs than the unbaited trap in every household for the dominant species at each location, and the advantage was smaller but still clear for the less common species. The baited trap was also positive more often. A trap that is positive more often is more sensitive at low vector density, which matters for early warning, when house-level indices are low. The field data also show a clear habitat separation: 81% of eggs collected indoors were *Ae. aegypti*, while 93% of eggs collected outdoors were *Ae. albopictus*. This matches surveys of larval habitats in Vietnam, in which *Ae. aegypti* dominates indoor containers and *Ae. albopictus* dominates outdoor and natural water sources in the north [40], and an earlier survey in Hanoi in which *Ae. aegypti* was associated with household concrete water-storage tanks, whereas *Ae. albopictus* was associated with discarded containers [41]. For surveillance in Hanoi, traps should therefore be placed both indoors and outdoors; an indoor-only system would largely miss *Ae. albopictus*.

Placing an identical baited and unbaited trap at the same site is an appropriate design for testing an attractant, because both traps share the same household, week and microhabitat, and because both traps were red and identical except for the infusion, the field trial isolates the effect of the attractant from that of trap design. The design also has implications for how the results should be read. The two traps stood 20 cm apart, so each household offered a choice between them. *Ae. aegypti* spreads its eggs among several sites during one gonotrophic cycle [12], and the two traps therefore competed for the same females. The rate ratios measure relative preference, not how many more eggs a baited trap would collect if used alone; the unbaited trap may have received fewer eggs than it would have without a neighbour. A no-choice design, with baited and unbaited traps in separate households, would estimate how much the attractant raises the catch of a single trap.

Beyond surveillance, ovitraps that kill the eggs, larvae or ovipositing females can reduce *Aedes* populations when they are deployed at high density across an area. Autocidal gravid ovitraps reduced *Ae. aegypti* density by 79% in Puerto Rico [42], and lethal ovitraps were well accepted by residents and reduced *Ae. aegypti* numbers in some, but not all, mass-trapping interventions in Australia [16,43]. Reviews conclude that such interventions can work, but that the evidence that they reduce dengue is still of low certainty [13,44]. Our trap prevents adults from emerging through its stainless-steel mesh, but the present study did not measure adult density or emergence, and any control effect requires a separate, area-wide evaluation.

The trap and attractant evaluated here are also safe, inexpensive and environmentally friendly, which matters for use inside homes and at scale. The trap contains only tap water and plant material and releases no insecticide, so it can be placed in living rooms used by children and adds no selection pressure for insecticide resistance, which is already widespread in Vietnam [7,8]. Mass-trapping programmes based on insecticide-treated ovitraps face the opposite problem, because their killing agent becomes ineffective where mosquitoes are resistant [13]. Lucky bamboo is a common ornamental plant sold cheaply in Vietnamese markets, the other trap materials are inexpensive and reusable, and the spent plant material is biodegradable. Neglected ovitraps can themselves become productive larval habitats [13]; in our design the stainless-steel mesh stops any adults from emerging, and the water and plant material are replaced every week. Together with the absence of electricity, CO2 or batteries, these features make the trap suitable for community-based surveillance by households or local health workers, as proposed for other locally sourced plant baits [26,27]. A cost analysis per trap and per week of operation, and an assessment of household acceptance, would strengthen this case.

This study has several limitations. The laboratory tests used colony mosquitoes, five replicates per comparison and fixed trap positions within each cage, so position effects cannot be excluded. The color test included seven of the nine possible body and float combinations. The lucky bamboo infusion was not characterised chemically or microbiologically, and its attractiveness may vary with plant age, amount and soaking time. The field trial was carried out in one ward of Hanoi during a single season, without measures of adult density or dengue incidence. Future work should standardise the infusion, identify its active volatiles, measure its effect in a no-choice design, and test it at scale in cluster-randomised settings.

## Conclusions

In this study, adding lucky bamboo infusion to a red ovitrap made from inexpensive local materials increased the number of Ae. aegypti and Ae. albopictus eggs collected, compared with an identical unbaited trap placed beside it in households in Hanoi. Lucky bamboo is cheap, locally available and does not involve insecticides, which makes it a candidate attractant for ovitrap-based surveillance. The two species differed in where they laid eggs and, in the laboratory, in which infusion they preferred, suggesting that traps may need to be placed both indoors and outdoors. These findings come from a single site and season, and from a paired design in which baited and unbaited traps competed for the same females. Further studies are needed to standardise the infusion, to confirm its effect in other settings and in no-choice designs, and to assess its value for routine surveillance and vector control.

## Declarations

### Ethics approval and consent to participate

The study protocol was approved by the Institutional Review Board of the National Institute of Malariology, Parasitology and Entomology (Decision No. 707/QĐ-VSR, 29 June 2026). Informed consent was obtained from the head of each participating household before traps were placed.

### Data availability

Laboratory replicate counts are provided in Supplementary Table S1. Household-level weekly field data are available from the corresponding author on reasonable request.

### Author contributions

DVN, CDH and TQN contributed to Conceptualization, Methodology, Data curation, Formal analysis and Writing - original draft. DLB, TVN and TQV contributed to Investigation. PQT, TMD and DTBN contributed to Data curation and Formal analysis. TA and YM contributed to Methodology and Writing - review & editing. DNN and VLB contributed to Formal analysis and Writing - review & editing. TTT, HT and NV contributed to Writing - review & editing. All authors read and approved the final manuscript.

## Data Availability

All data produced in the present work are contained in the manuscript

## Acknowledgements

We thank the households of Dai Mo ward who hosted the traps, and the staff of the Department of Entomology, NIMPE, for rearing the mosquitoes.

---

**Supplementary Table S1.** Egg counts per trap in each replicate of the laboratory tests.

| **A. Colour test, *Ae. aegypti*** |  |  |  |  |  |
|  | **Rep 1** | **Rep 2** | **Rep 3** | **Rep 4** | **Rep 5** |
|---|---|---|---|---|---|
| Trap 1 (white body, white float) | 84 | 80 | 46 | 49 | 95 |
| Trap 2 (red body, white float) | 190 | 247 | 103 | 60 | 164 |
| Trap 3 (black body, white float) | 165 | 194 | 210 | 210 | 218 |
| Trap 4 (white body, red float) | 357 | 336 | 311 | 312 | 306 |
| Trap 5 (red body, red float) | 641 | 604 | 582 | 614 | 714 |
| Trap 6 (black body, red float) | 492 | 334 | 447 | 318 | 308 |
| Trap 7 (black body, black float) | 513 | 405 | 498 | 524 | 593 |
| **B. Colour test, *Ae. albopictus*** |  |  |  |  |  |
|  | **Rep 1** | **Rep 2** | **Rep 3** | **Rep 4** | **Rep 5** |
| Trap 1 (white body, white float) | 25 | 46 | 90 | 145 | 177 |
| Trap 2 (red body, white float) | 46 | 28 | 62 | 273 | 339 |
| Trap 3 (black body, white float) | 79 | 63 | 168 | 227 | 266 |
| Trap 4 (white body, red float) | 308 | 344 | 224 | 298 | 310 |
| Trap 5 (red body, red float) | 556 | 567 | 580 | 629 | 642 |
| Trap 6 (black body, red float) | 584 | 488 | 335 | 312 | 250 |
| Trap 7 (black body, black float) | 542 | 419 | 519 | 505 | 554 |
| **C. Attractant test, *Ae. aegypti*** |  |  |  |  |  |
|  | **Rep 1** | **Rep 2** | **Rep 3** | **Rep 4** | **Rep 5** |
| Lucky bamboo | 768 | 689 | 813 | 771 | 678 |
| Goosegrass | 512 | 447 | 525 | 512 | 398 |
| Crushed eggs | 134 | 187 | 145 | 189 | 143 |
| Crushed adult females | 468 | 511 | 438 | 489 | 527 |
| Tap water (control) | 134 | 136 | 98 | 176 | 167 |
| **D. Attractant test, *Ae. albopictus*** |  |  |  |  |  |
|  | **Rep 1** | **Rep 2** | **Rep 3** | **Rep 4** | **Rep 5** |
| Goosegrass | 623 | 567 | 556 | 612 | 598 |
| Lucky bamboo | 468 | 435 | 441 | 389 | 512 |
| Crushed eggs | 231 | 145 | 168 | 241 | 144 |
| Crushed adult females | 342 | 353 | 367 | 412 | 398 |
| Tap water (control) | 145 | 189 | 235 | 189 | 136 |

